# A new mechanical phenotyping tool for differentiating subtypes of dyssynergic defecation. Classification based on preload-afterload diagrams and anal relaxation analysis

**DOI:** 10.64898/2026.11.29.26369203

**Authors:** H Gregersen, Haibin Yao, D Sun

## Abstract

**Purpose:** Dyssynergic defecation (DD) is a common form of constipation that is difficult to diagnose and subtype. The Rome criteria define the symptoms of constipation. Physiological tests, including anorectal manometry (ARM), the balloon expulsion test (BET), and defecography, are often used to establish a diagnosis of DD. In this exploratory study, the Fecobionics device (hereafter referred to as Feco) was used to evaluate defecation dynamics in patients with suspected DD.

**Methods:** Rear and front pressures recorded during attempted evacuation were plotted as preload–afterload diagrams. All participants underwent ARM and BET. In 49 patients with suspected DD and 19 controls, the Feco bag was distended in the rectum until participants reported a desire to defecate or a volume cap of 80mL. Phenotypes and metrics were analyzed, and patients were classified into subgroups based on their phenotypes.

**Results:** Urge volume, expulsion duration, the number of evacuatory contractions, and the combined logistic regression model showed good discrimination (area under the ROC curve >0.74). Preload–afterload plots traced clockwise curves in controls and showed various abnormal patterns in patients who strained, generated low expulsion pressures, or exhibited signs of pelvic floor dyssynergia. Relaxation curves differed distinctly among DD subgroups. The sensitivity, specificity, and positive predictive value for detecting phenotypic abnormalities using preload–afterload plots were 0.91, 0.90, and 0.96, respectively, indicating good discrimination and better performance than ARM and BET.

**Conclusions:** This exploratory study suggests that Feco preload–afterload metrics hold promise as a tool for mechanical phenotyping.

**Study highlights:** *WHAT IS ALREADY KNOWN ON THIS SUBJECT:*

- The pathophysiology of defecation disorders has been described in numerous studies.
- Disagreement exists between results of anorectal tests, and they correlate poorly with symptoms.

*WHAT THIS STUDY ADDS:*

- We used the Feco device in patients with suspected dyssynergic defecation and compared with a cohort of control subjects.
- Novel defecatory pressure preload-afterload diagrams with limits for abnormality are presented beyond what is possible with conventional technology.
- The preload-afterload signatures showed differences between groups and subtypes of dyssynergic defecators, and the ROC characteristics were higher for Feco than other technologies.

*HOW THIS STUDY MIGHT AFFECT RESEARCH, PRACTICE OR POLICY:*

- The exploratory analysis proved important for subtyping of patients with suspected dyssynergic defecation, which is a prerequisite for development of clinical decision support tools, optimal treatment and prediction of treatment outcomes.
- The test is quick and does not require capital equipment, i.e., can be used closer to the point-of-care.

## Introduction

Defecation is a complex physiological process by which stool is eliminated from the body [1–3]. When evacuation is disrupted, symptoms such as fecal incontinence and constipation may develop [4]. Defecatory disorders affect 20% of the population, and their incidence is rising, likely because of population aging and greater attention from the healthcare system.^1,4^ These disorders pose a major healthcare burden and can be difficult to diagnose and treat [4]. Constipation refers to the abnormally delayed or infrequent passage of stool, which is usually dry and hard. It may be accompanied by pain during defecation. Chronic constipation affects 12–19% of adults in the United States [5,6], where annual spending on laxatives alone exceeds $800 million.⁷ Chronic constipation is associated with a variety of underlying causes [8–10]. The Rome criteria are widely used to diagnose chronic constipation and help distinguish cases of chronic functional constipation.^11,12^ The three major subtypes of constipation are dyssynergic defecation (DD), normal-transit constipation, and slow-transit constipation. About 50% of patients evaluated for chronic constipation have DD [5]. Management options for these patients are limited because multiple factors govern defecation and continence and because current diagnostic tests have difficulty identifying the precise cause of DD.

The severity of DD can be assessed using constipation scores [13], but diagnosis requires instrumented testing of anorectal function. Anorectal function can be assessed using anorectal manometry (ARM), the balloon expulsion test (BET), and defecography [14–19]. These tests are complementary and assess different aspects of defecation. ARM measures anorectal pressures, BET measures balloon expulsion time, and defecography evaluates rectal emptying, the anorectal angle, diameters, and anorectal anatomy. Results from these tests often disagree and correlate weakly with symptoms and treatment outcomes [4,20]. There is an unmet need for new devices and testing protocols that are physiologically relevant and easy to use, clarify the mechanics of defecation, and help identify the mechanisms underlying DD.

Fecobionics (hereafter referred to as Feco) is an FDA-cleared insertable device that simulates stool and combines ARM and BET with assessment of the anorectal angle in a single examination. Some versions also measure other defecographic parameters, such as anal diameter [21–25]. As the device enters the anal canal, Feco allows assessment of anal opening and relaxation without disrupting defecation. Various metrics have been developed in clinical trials [26–31]. The preload–afterload diagram, which plots pressure at the front (aboral end) of the device against pressure at the rear (oral end), has provided a useful graphical representation of defecation attempts [23,26,29,31].

The aim of this exploratory study was to investigate in detail the defecatory preload-afterload properties in patients with suspected DD compared to control subjects with the purpose of subtyping patients. Specifically, we aimed to define limits for normality and abnormality and describe the receiver operating characteristics (ROC), i.e., sensitivity and specificity of the test in controls and a cohort of patients with suspected DD. It was not a primary aim to compare single parameters with current state-of-the-art anorectal function technology. Rather overall data on normality/abnormality, i.e., sensitivity, specificity and likelihood ratios were compared.

## Methods

### Subjects

A total of 49 patients of Asian origin with suspected DD attending the functional colorectal surgery clinic at Prince of Wales Hospital were included in the study together with 19 control subjects. A Caucasian patient was excluded to avoid confounding the material. Four additional studies were done on Asian patients but were excluded due to technical issues (often a faulty pressure sensor). We excluded patients with mixed DD and fecal incontinence and patients with symptoms indicating slow colon transit constipation. Patient inclusion was based entirely on clinical symptoms suggestive of dyssynergic defecation (such as straining and incomplete evacuation), rather than a pre-established physiological diagnosis of dyssynergic defecation. This strategy was chosen deliberately to allow for unbiased ROC curve construction and diagnostic performance evaluations without introducing circular reasoning or selection bias. DD is characterized primarily by failure of pelvic floor and anal muscles to coordinate properly during attempted defecation, leading to symptoms such as difficulty evacuating stool, excessive straining, sensation of obstruction, incomplete evacuation, and prolonged toileting, which to some degree distinguishes it from motility disorders of the colon, e.g., slow colon transit constipation [32]. Defecography data was available for some patients as part of the clinical workup. ARM and BET were done as described further below. The final clinical decision on the type of constipation was based on a combined evaluation of symptoms and test results. The lower age limit was 18yrs. No upper limit was imposed. Data were obtained on age, sex, health status, BMI, symptoms, diseases and previous treatments. Questionnaires were used to obtain data using the Wexner constipation scoring system [13]. Patient data were compared to an age- and sex-matched group of 19 control subjects studied with Feco, ARM-BET, and constipation symptom scores.

Feco and ARM-BET experiments were done in randomized test order on the same day in most cases with appropriate time between the tests. All subjects had the tests completed. Constipation scores <8 were considered normal [13]. The protocol is listed at www.clinicaltrial.gov with Identifier: NCT03317938. For ARM, any abnormality detected, not necessarily dyssynergia but also findings such as anal hypomotility was regarded as abnormal. BET expulsion time > 2 minutes was considered abnormal.

### Ethics statement

The Joint CUHK-NT East Cluster Clinical Research Ethics Committee approved the protocol (ref. no. 2017.122). Informed consent was obtained from all subjects. All methods were carried out in accordance with relevant guidelines and regulations.

### Feco

The Feco design has previously been described in detail and is sketched in figure 1A [21–24]. The probes were manufactured by Maxwell Electronic Technology Co. (Chongqing, China). Each probe was 10 cm long, had an outer diameter of 12 mm, and was made of medical-grade silicone rubber (PS6600, Yipin Mould Material Ltd., China). The device contained circuit boards and pressure sensors (MS5837-30BA, TE Connectivity, USA) positioned at the front of the core, inside the bag, and at the rear of the core. The front and rear sensors were oriented along the device’s trajectory, and only pressure data from these two sensors were analyzed.

**Figure 1.**
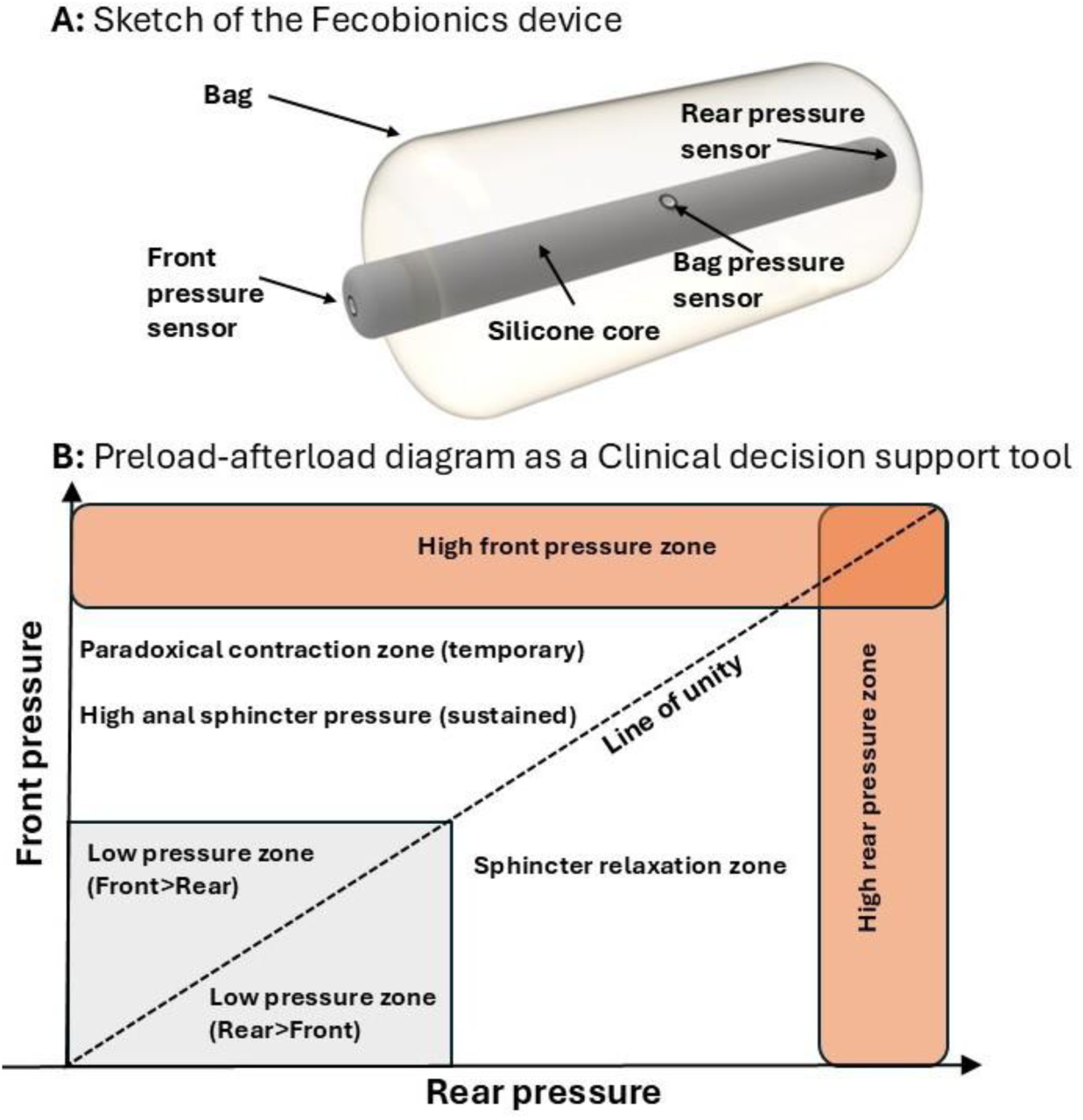
Sketches of the Feco device and the preload-afterload diagram. **Top)** The Feco device with silicone core, pressure sensors and bag. The wires for data transmission and power supply are not shown. **Bottom)** The preload-afterload diagram where the rear pressure is the preload and the front pressure the afterload. The line of unity shows where the two pressures are equal. If above the line, the front pressure is higher than the rear pressure severely impeding evacuation. Based on the data obtained in this study abnormality limits are added, e.g., rear pressures below 100 cmH_2_O and above 220 cmH_2_O are abnormal.

An 8 cm long polyester–urethane bag with a wall thickness of 30 μm spanned most of the core. The spherical bag could hold up to 120 mL of saline without stretching and had a maximum diameter of 6 cm. A thin tube extending from the front of Feco connected the bag to a saline-filled syringe.

The consistency of Feco corresponds approximately to type 4 (range 3-4) on the Bristol stool form scale [33]. This range is found in +60% of control subjects [33]. Four wires inside a tiny tube extended from the front to the USB port of a computer for power supply and real time data transmission and collection, computation, and display of data on the graphical user interface. Validation data has been published [22].

### Procedures

Participants were asked to empty their rectum before functional testing if they were able to do so. To keep testing conditions as natural as possible, no enema was administered. Testing took place in a private room. Before Feco insertion, a digital rectal examination was performed to assess anal tone, check for abnormalities, and verify that the lower rectum was empty.

Feco was manually inserted into the rectum while participants lay on their left side with the hip flexed. Participants then moved from the bed to a commode chair and sat upright. After resting for approximately 3 minutes, they were asked to cough twice and squeeze the anal sphincter twice. Pressure changes recorded by the front sensor during coughing and squeezing confirmed correct device placement. The squeezes also confirmed that participants could voluntarily contract the anal sphincter. As in previous studies, the bag was distended until participants reported a desire to defecate or until the volume reached 80 mL (the protocol cap), whichever occurred first, i.e., a sensation-volume capped protocol. The final distension volume was recorded. Participants were asked to evacuate Feco after the investigators left the room. If a participant did not evacuate the device within 2 minutes, it was gently withdrawn by pulling on the connecting tubes.

Device safety was assessed during and after the procedures by feedback from the subjects studied as well as from the recorded data. The bag was inspected for leaks, and the device was inspected for malfunction or damage. Safety issues and adverse effects were characterized and reported as unanticipated adverse device effects. Subjects were instructed to contact the physician clinically responsible for the project if they experienced any problem after leaving the clinic.

ARM with BET was conducted with a standard single-use water-perfused 8ch anorectal catheter (G-90150, MMS, Enschede, Netherlands). It was inserted with the subjects lying in left lateral position with bent hips and knees. The bag was placed in the rectum, and pressure was measured at 0.5cm distance in the anal canal and rectum. Resting anal pressure, maximum anal squeeze pressure, pressures during the push procedure (simulated defecation), the recto-anal inhibitory reflex (RAIR), urge volume, maximum tolerable volume, and expulsion duration for the 50ml balloon were evaluated. BET was done on the commode. The investigators left the room during BET defecation.

### Data Analysis

Analysis of ARM-BET and Feco data was done independent of each other by two experienced investigators. ARM-BET data were analyzed according to internationally recognized standards. Multiple Feco parameters were evaluated including the constipation score, urge volume, expulsion duration, and pressure amplitudes from the rear and front sensors. The pressure data were plotted as function of time and as a preload-afterload diagram [2,23,26–28]. Front pressure plotted as function of rear pressure represents preload-afterload conditions. Figure 1B shows a schematic preload-afterload diagram as a new mechanical phenotyping tool. The cutoff values were determined in this study for DD diagnostics based on patient data. Preload-afterload pressure data were filtered using a 20-point average filter to reduce noise. Supplementary Figure 1 provides schematic examples of dyssynergia phenotypes and how to interpret the data.

Based on phenotypes encountered in this study, several subtypes of patients were defined, i.e., 1) straining, which were further divided into high pressure and normal pressure straining with cutoff at 180cmH_2_O for the front pressure. Straining was characterized as multiple evacuatory contractions without significant relaxation (slope change), 2) high pressure evacuation with rear pressure exceeding 220cmH2O, 3) low expulsion pressure (rear pressure <100cmH_2_O), and 4) dyssynergic pattern. The latter had three key elements, namely paradoxical contractions (front pressure instantly exceeds rear pressure), a steep front pressure increase (>10cmH_2_O/s without exceeding the rear pressure), and reverse (counterclockwise) loops. Just one of the three elements would be enough for the dyssynergia subtype. Optimal cut off values separating normal from abnormal were determined for most metrics.

A parameter of anal relaxation was determined. Anal relaxation during evacuatory contractions was evaluated at the front pressure peak at maximum contraction pressure during the first five contractions. The parameter did not take the precontraction anal pressure into account. The value zero was assigned after subjects evacuated the devices, i.e., if evacuated during the fourth contraction, contraction no 5 would have the value zero. Hence, it is a front-pressure-based index of relaxation. Diagrams showing average values and confidence intervals were generated. Though data was not dependent on the magnitude of the raw data, diagrams were also generated for indexed data (first contraction had value 1). Less than 50% anal sphincter pressure reduction relative to the amplitude at the first contraction within the first five contractions was considered abnormal.

### Statistics

Shapiro-Wilk normality test was used to demonstrate if the data was normal distributed or not. For parametric data, t test was used where appropriate, and data are reported and plotted as mean±SEM. Mann-Whitney rank sum test was used for non-parametric data. Chi-square and Fishers exact test were used for 2x2 tables. We evaluated how well Feco, ARM, and BET distinguished symptomatic patients from healthy controls. A logistic regression model was used to combine the effect of basic metrics for ROC analysis. Diagnostic performance of ARM, BET and Feco was evaluated using sensitivity, specificity, positive likelihood ratio (LR⁺), and negative likelihood ratio (LR⁻). Inconclusive ARM results were excluded from the primary analysis. Results were considered statistically significant when P<0.05 (2-tailed).

### Patient and Public Involvement

Patients were not involved in the development of the research question and outcome measures informed by patients, in design of the study, or in the recruitment to and conduct of the study. The results will not be disseminated to study participants. The burden of the intervention was assessed by patients themselves.

## Results

All subjects were Asians living in Hong Kong. Forty-nine DD patients (36F/13M, age 54.0±2.1 years) and 19 control subjects (14F/5M, age 55.1±3.4) were analyzed. The weight, height and BMI in the patient group were 59.4±1.3 kg, 161±1 cm, and 23.0±0.4 kg/m^2^ respectively, compared to 55.2±2.2 kg, 161±2 cm and 21.5±0.8 kg/m^2^ in the control group. None of these values differed between groups (p>0.3). The average Wexner constipation score was 13.3±0.6 in patients compared to 1.0±0.3 in the control group (p<0.001). No subject from the NS group had constipation scores above 5. 84% of control subjects had score 2 or lower. The average duration of constipation symptoms was 10 years. About a quarter of the patients reported occasional rectal bleeding. Only few patients reported co-existing diseases that were not believed to affect anorectal function (dermatitis herpetiformis, hyperlipidemia, diabetes mellitus, hypertension, gastro-esophageal reflux disease, and coronary artery disease). Fifteen patients had abnormal defecography while 14 had normal defecography (rectoceles were not per se regarded as abnormal). For 20 patients we could not gather defecography data. Defecography was not done in control subjects. ARM and BET data are reported below and in Table 2.

None of the subjects (controls or with constipation symptoms) reported pain, discomfort, or bleeding from the anus during or after the experiments. Device and procedure safety incidents did not occur with Feco or ARM-BET.

### Control subject reference group

Descriptive statistics of basic metrics are provided in Table 1 for the 19 control subjects together with data for the whole patient group. For the maximum urge volume only two subjects reached the protocol cap at 80mL volume. None of the subjects used more than 60 seconds to evacuate the device, only four subjects used more than 20 seconds. For the maximum rear pressures during evacuatory contractions, only one had pressure below 100 cmH_2_O and three had pressures between 200-219 cmH_2_O. All others were in between. These numbers were important for determining the most optimal cut-off for abnormal/normal using simple analysis. For the number of evacuatory contractions, only three subjects needed more than 5 contractions to evacuate the device (two subjects used six and one used 13 contractions).

**Table 1.** Basic Feco metrics. Urge volume, evacuation duration, number of evacuatory contractions and the combined model had good discriminatory value whereas pressure amplitudes did not.

|  | **Dyssynergic defecation patients** | **Control subjects** | **P value** | **Optimal cut-off value (classify as patient if):** | **Sensitivity, specificity, accuracy, AUC** |
|---|---|---|---|---|---|
| Urge volume (mL) | 64.5±2.8 | 44.0±5.1 | <0.001 | ≥ 65 | 0.604<br>0.789<br>0.657<br>0.749 |
| Evacuation duration (sec) | 59.4±6.8 | 17.6±3.2 | <0.001 | ≥ 20 | 0.714<br>0.789<br>0-735<br>0.781 |
| Maximum rear pressure (cmH<sub>2</sub>O) | 138.1±8.5 | 146.7±10.4 | >0.5 | ≤ 99 | 0.347<br>0.895<br>0.500<br>0.560 |
| Maximum front pressure (cmH<sub>2</sub>O) | 103.1±7.9 | 97.9±11.1 | >0.5 | ≤ 98 | 0.625<br>0.579<br>0.612<br>0.531 |
| Number of evacuatory contractions | 8.5±1.1 (median 5) | 3.4 ± 0.7 (median 2) | <0.02 | ≥ 3 | 0.837<br>0.579<br>0.765<br>0.747 |
| Combined logistic regression model |  |  |  | ≥ 0.746 | 0.750<br>0.895<br>0.791<br>0.845 |

Figure 2 shows representative examples of pressure-time plots and preload-afterload plots for two control subjects. One of the subjects evacuated the device in one contraction, the other used three contractions. During the evacuation attempt, the rear and front pressure increased simultaneously at the beginning. However, the front pressure soon deviated from the rear pressure, indicating anal relaxation while the intrarectal pressure continued to build up. The loops were clockwise.

**Figure 2.**
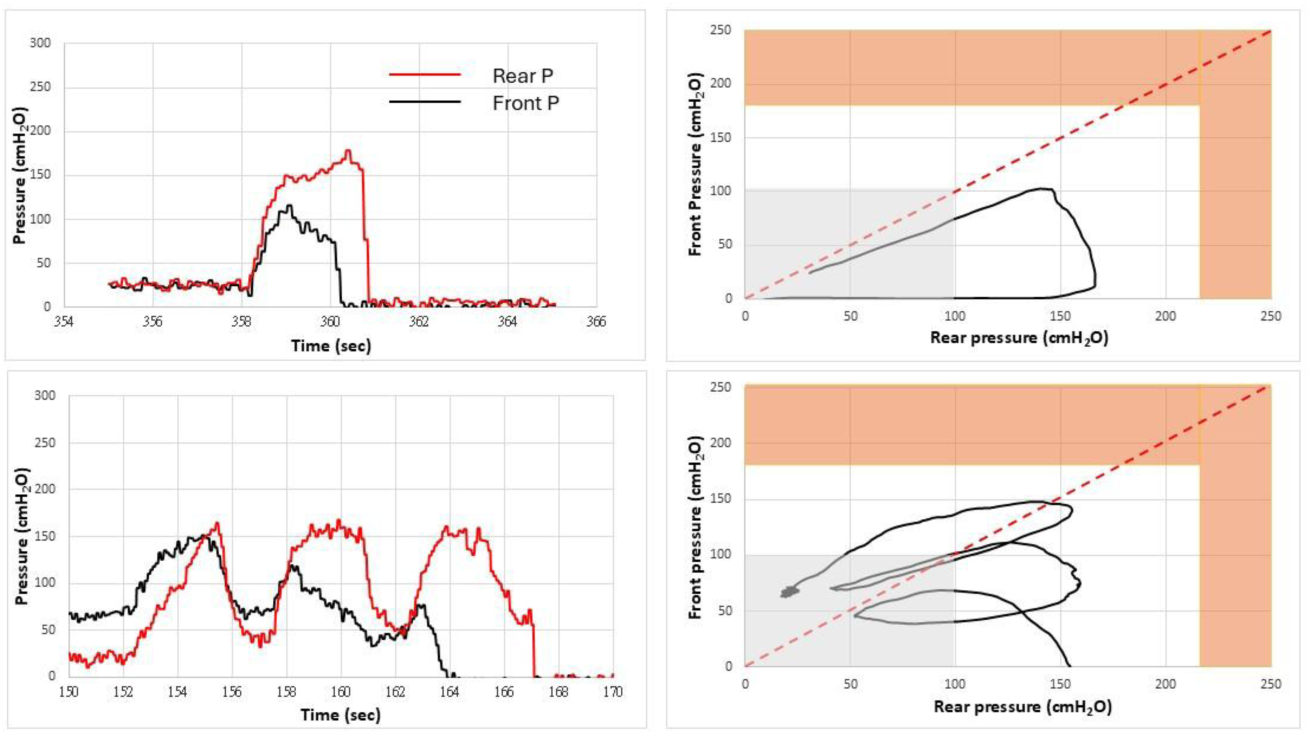
Representative examples of defecations from two control subjects with left panels being pressure-time plots and the corresponding preload-afterload diagram to the right. The subject at the top evacuates the device using one contraction whereas the second subject uses three contractions. Both show good relaxation ability, and the maximum amplitudes are in the normal range of the diagrams. See Supplementary material for an explanatory figure and description.

Anal relaxation during evacuatory contractions was further evaluated at the front pressure channel at the peaks of the first five contractions or less if the device was evacuated in less contractions. Relaxation diagrams with raw and indexed values are shown in Figure 3. The anal relaxation parameter did not depend on the initial magnitude. Seventeen of the 19 subjects achieved more than 50% relaxation during the first five contractions. The two who used more contractions had no other abnormal metrics indicating DD. For the preload-afterload diagram (see below), a dyssynergic indicator (paradoxical contraction, steep vertical front pressure increase, or reverse contractions) was found in two of the control subjects, though these abnormalities were minor. No other dyssynergic pattern was found in control subjects, as well as there were none with straining pattern. Thus, two of 19 subjects showed abnormality (10.5%).

**Figure 3.**
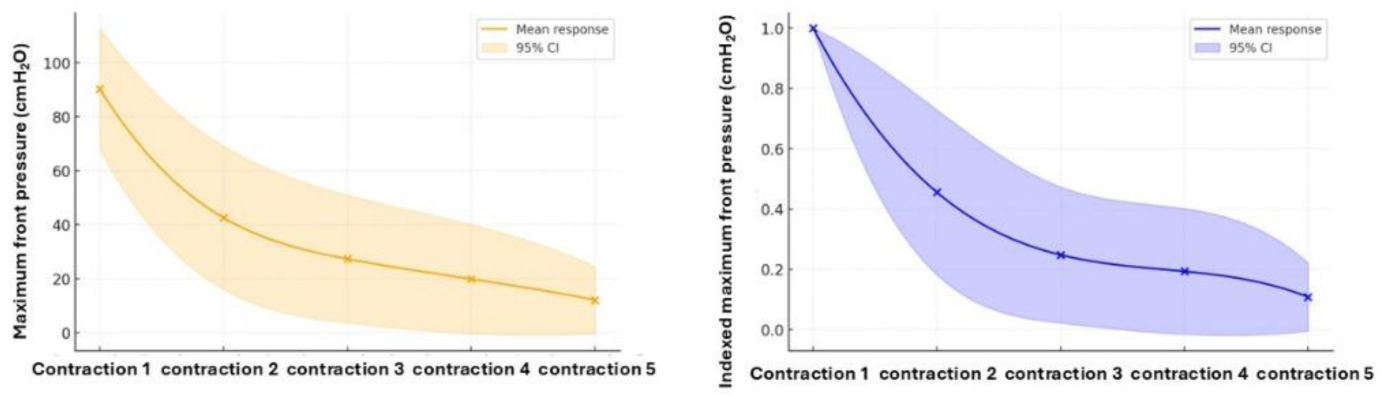
Relaxation plots based on raw data (left) and indexed data (right) for the control subject group. The maximum front pressure was measured at the first five defecatory contractions. The average and 95% confidence intervals are shown. The relaxation ability was good in control subjects, e.g., the upper confidence interval indexed curve already showed more than 50% relaxation at the third contraction.

### Patient group

The patients had higher urge volume, longer expulsion duration, and more defecatory contractions compared to control subjects (Table 1). The table also shows the optimal cutoff value between groups and the sensitivity, specificity, accuracy and Area Under the ROC Curve (AUC) for the comparison. Representative ROC curves are shown in Figure 4. The urge volume, expulsion duration, number of evacuatory contractions and the combined logistic regression model showed good discriminative ability (AUC >0.74) with the combined model overall being the best. To further improve the metrics, we analyzed preload-afterload diagrams. From the basic data and preload-afterload patterns, it was evident that several subtypes existed.

**Figure 4.**
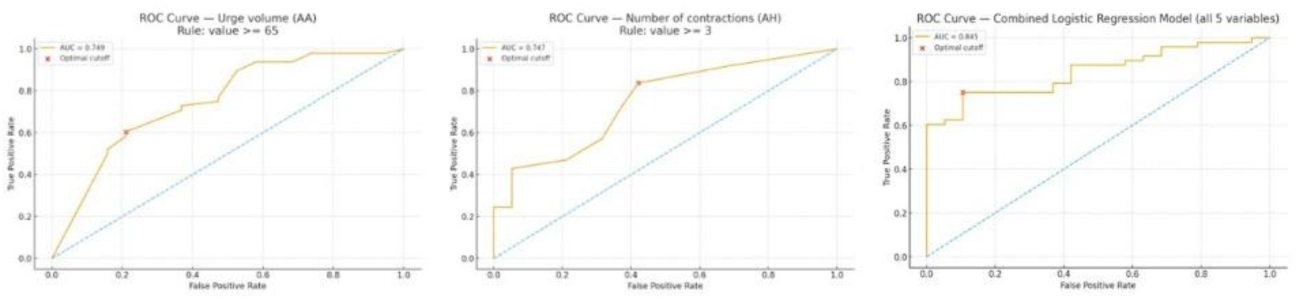
ROC graphics for simple Feco measures, i.e., urge volume and number of contractions. The curve to the right is from the combined logistic regression model that had the best outcome.

### Preload-afterload diagrams and subtyping patients

Based on data clusters demonstrating separate groups of high- and low-pressure defecators, normal limits for the preload-afterload data were determined. It was considered normal if the maximum rear pressure was below 220 cmH_2_O and the maximum front pressure was below 180 cmH_2_O. Low pressure limits were 100 cmH_2_O for both the rear and front pressure. Figure 5 shows six characteristic phenotypes of straining, high pressure, low pressure and dyssynergia indicators. Straining could further be divided into high pressure straining or normal pressure straining. For both groups it was evident that significant relaxation did not occur (see below) and they were not able to evacuate the device. Another characteristic subtype was those with low contraction (rear) pressure, i.e., they did not generate high abdominal-rectal pressure. The most important group was those with dyssynergic indicators. Figure 5 shows representative examples of such patients and the indicators. The groups as well as other groupings are detailed further below.

**Figure 5.**
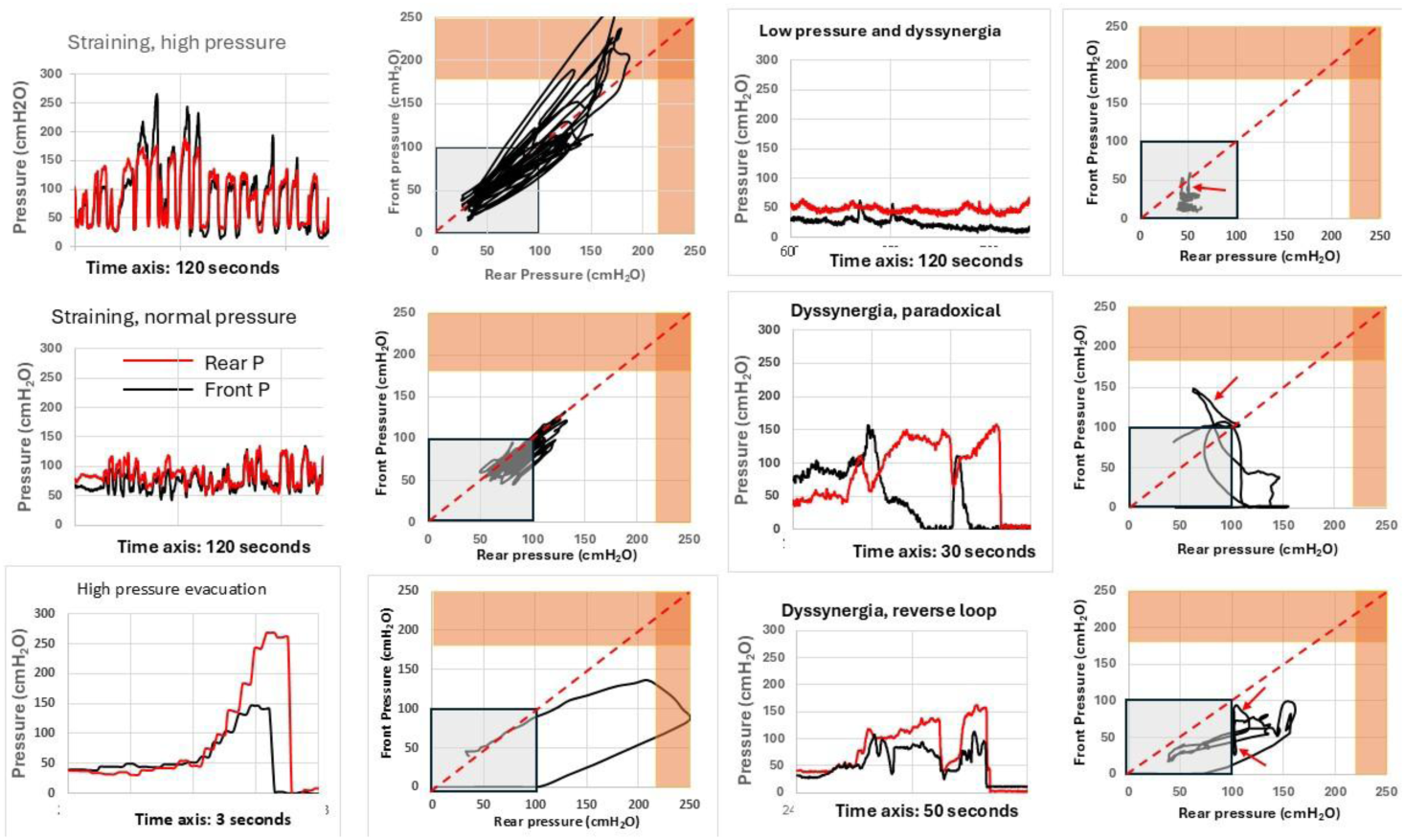
Representative pressure-time data and preload-afterload diagrams for six patients with dyssynergia. The patients show distinct and very different phenotypes, e.g., some with straining at high or normal pressure levels, whereas others clearly have a dyssynergic pattern. The red arrows in the right diagrams show specific dyssynergic indicators such as paradoxical contraction, reverse loops and steep front pressure increase.

### Associations for specific subtypes and special groups

Below are listed some important subtypes and differences. If not listed, nothing obvious was observed. The conclusions are based on Chi-square or Fisher Exact tests with the whole DD group as reference.

- **Straining.** Eight patients. 5M/3F, marginally older patients, five had urge volume 80mL, all took 120 seconds and had many contractions. Six of the patients were in the normal contraction pressure range whereas two patients exceeded the pressure limit, i.e., high-pressure straining. <u>Statistical conclusion.</u> Overrepresentation of males, urge volume 80mL, non-evacuators, and those who could not relax >50%.
- **High rear pressure (>220 cmH_2_O).** Four patients. 3M/1F, two did not evacuate the device and strained whereas two others evacuated very fast. No dyssynergia patients in this group. <u>Statistical conclusion.</u> Overrepresentation of males and underrepresentation of dyssynergia.
- **Low rear pressure.** Seventeen patients. 2M/15F. Slightly higher constipation scores and all five patients with the highest constipation scores were in this group. Fifteen patients (88%) had dyssynergia (14 with paradoxical contraction) and the degree of dyssynergia seemed more severe. Nine patients did not reach anal relaxation >50%. <u>Statistical conclusion</u> Overrepresentation of patients with high constipation scores.
- **Dyssynergia.** Thirty-three patients where 27 were female and six were males. Most had paradoxical contractions. Ten of the patients did not evacuate the device. Four patients did straining in the normal pressure range. Eleven patients did not reach anal relaxation >50%. <u>Statistical conclusion.</u> None of the associations described above were significant.
- **The five subjects with highest constipation scores.** All five were females. All had low rear pressure. None strained during the evacuation attempt. All had paradoxical contractions and steep front pressure increase. Three patients in the group had reverse loops. <u>Statistical conclusion</u> Overrepresentation of patients who are females, low rear pressure, dyssynergic defecation, and underrepresentation of straining.
- **Subjects reaching the protocol cap at 80mL urge volume.** Twenty-four patients reached the protocol cap. Eight were male and 16 were female. Six strained during the evacuation attempts. Eighteen had dyssynergia. Fourteen patients did not reach 50% anal relaxation. <u>Statistical conclusion.</u> Patients with dyssynergia were overrepresented in this subtype.
- **Patients with normal phenotypes.** All four subjects were females. None reached the protocol cap, i.e., maximum volume of 80 mL, and the average evacuation duration was 12 seconds using 1-5 contractions. All pressures were in the normal range. <u>Statistical conclusion.</u> Overrepresentation of females and underrepresentation of hyposensitive patients.

Most of the above information for subgroups is outlined as a subtyping matrix in Figure 6. Furthermore, in comparison with the Rao classification, it is of interest to know that of the patients who generated adequate pressure (100 cmH_2_O or above), 23 showed anal sphincter relaxation whereas 9 did not. Twelve patients with normal pressure had paradoxical contractions whereas 19 did not have paradoxical contractions (see the Discussion).

**Figure 6.**
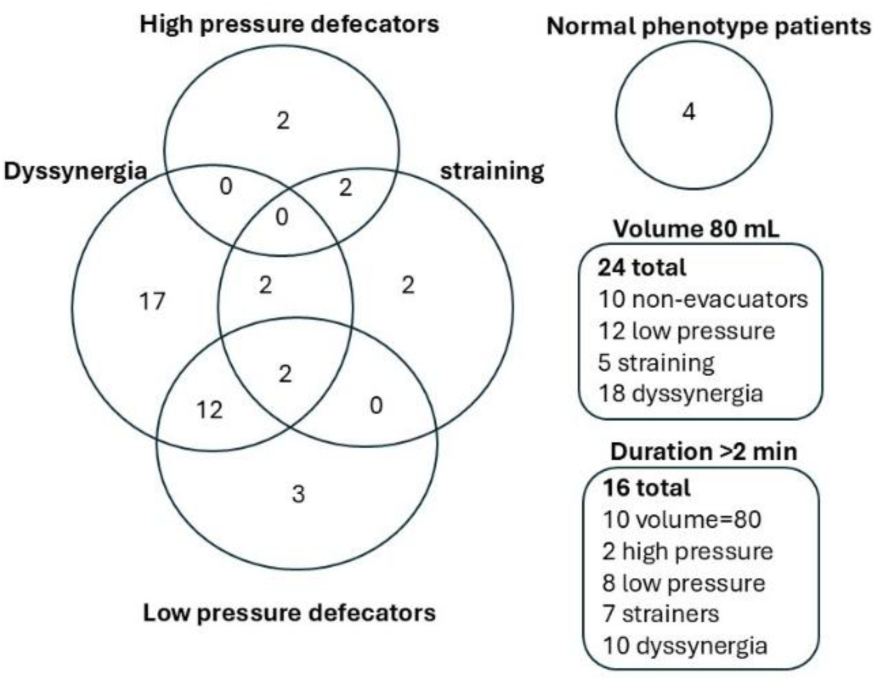
A matrix showing subtyping results from the study. Four groups are displayed in the left matrix from where most patients suffered from dyssynergia and were low pressure defecators. The matrix excludes patients whose only abnormality was a front pressure above 180 cmH₂O.”

Relaxation diagrams were plotted for the whole patient group and for the three major subgroups (Figure 7). The whole group clearly showed diminished relaxation capability compared to the control group (Figure 3). The straining group showed an increasing trend, i.e., less anal relaxation, whereas the Low Rear Pressure subgroup showed a steady decline across contractions. Finally, the Dyssynergia subgroup had a slight rise at contraction 2, then shows a progressive drop through contraction 5.

**Figure 7.**
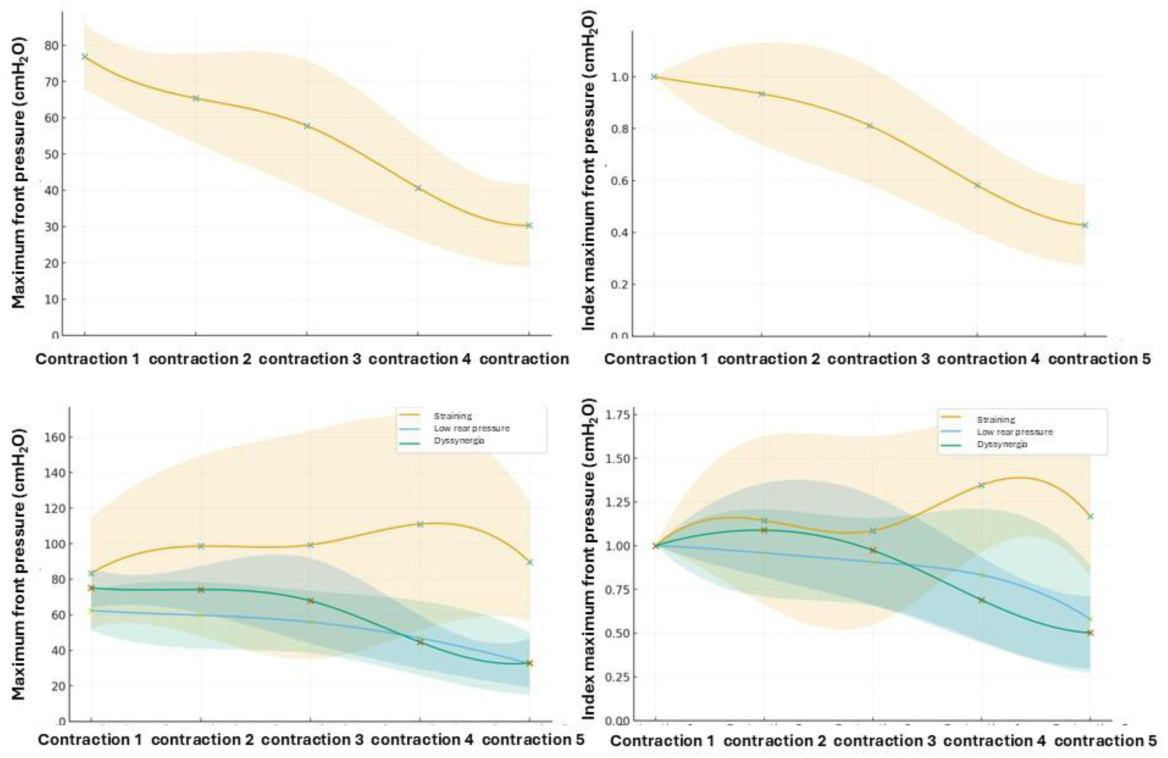
Anal relaxation graphics for raw and indexed data for the whole group of dyssynergic defecation patients (top) and for distinct subtypes (bottom). The data are from the front pressure sensor at the first five contractions. The graphs show that the patients have much less relaxation capability compared to control subjects (Figure 3), and that especially patients who strain are not good at relaxing the anal sphincter.

Taking metrics analyzed from the preload-afterload nomogram into account, two of the 19 control subjects had slightly abnormal profiles, and four of the 49 patients had normal profiles. Thus, the sensitivity and specificity were 91.8% and 89.5% with accuracy and AUC of 91.2% and 0.91. Figure 8 shows the ROC curve. This was a clear improvement compared to the individual parameters and the combined logistic regression model (Figure 4 and Table 1), i.e., the discriminative ability was very high for Feco. ARM-BET data listed under Reference recordings and Feco data were used to generate ROC curves as shown in Figure 8. Feco clearly demonstrated the best discriminative ability. Sensitivity did not differ significantly between Feco and ARM (McNemar p>0.05) whereas statistically significant difference in specificity favoring Feco (McNemar p<0.01). The positive likelihood ratio was substantially higher for Feco (LR⁺ 7.81, 95% CI 2.12-28.77) than for ARM (LR⁺ 1.24, 95% CI 0.98-1.57). Unpaired log-likelihood ratio comparison confirmed this difference (p<0.01). Negative likelihood ratios were similar between devices (ARM 0.11, 95% CI 0.0135-0.94 vs Feco 0.09, 95% CI 0.0356–0.240; p>0.5). Comparing Feco and BET statistically, LR⁺ was 8.72 (95% CI 2.3–33.1) and LR⁻ was 0.091 (95% CI 0.035–0.24) for Feco. LR⁺ was ∞ (95% CI 2.7–∞) and LR⁻ was 0.49 (95% CI 0.36–0.67) for BET. LR⁺ did not differ between Feco and BET (p>0.05) whereas Feco had statistically superior LR⁻ (p<0.0001).

**Figure 8.**
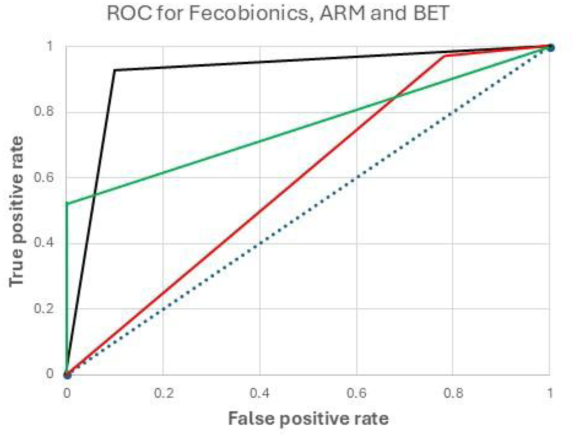
ROC graphics for the Feco, BET and ARMs data. Especially ARM had bad characteristics due to low specificity (high false positive rate). BET was better not least for a low false positive rate. Overall, Feco obtained the far best curve with sensitivity and specificity approximately 90%.

### Reference recordings

Though this study did not aim to compare individual parameters with current state-of-the-art technologies, it is of interest to analyze sensitivity and specificity. ARM showed abnormal results in 44 of 45 patients (the remaining were inconclusive) and in 15 of the 19 control subjects (Table 2). This resulted in 97.8% sensitivity, 21.1% specificity, 75.0% accuracy, and AUC 0.59. Hence, ARM identifies almost all patients as abnormal but has poor ability to correctly identify controls (many false positives). Therefore, ARM has only modest discriminative ability (close to random guessing). This is consistent with the literature [32,34].

**Table 2.** Number of subjects and type of ARM abnormalities. The upper cut-off limit for propulsion pressure was 100mmHg, the cutoff for anal relaxation during push was 20% anal pressure decrease. The normal range for anal resting pressure was 33-101mmHg and the normal range was maximum tolerable rectal volume was 65-285mL. BET data are provided in the text.

| **Anorectal manometry abnormalities** | **Patients (49 total)** | **Control subjects (19 total)** | **Comments** |
|---|---|---|---|
| Abnormal push | 42 | 15 | **Patients**: 25 had low propulsion pressure, 27 had lack of anal relaxation and 38 had paradoxical contractions.<br>**Control subjects**: six had low propulsion pressure, 7 had lack of anal relaxation and 15 had paradoxical contractions. |
| Abnormal resting anal pressure | 8 | 2 | **Patients**: 7 high and 1 low pressure<br>**Control subjects**: One low and 1 high pressure |
| Abnormal sensation | 5 | 0 | **Patients**: Three hyposensitive, 2 hypersensitive |
| Lack of RAIR or impaired relaxation percentage | 9 | 2 | **Control subjects:** The two subjects showed impaired relaxation percentage (borderline) |
| Anal hypocontractility | 3 | 0 |  |
| Inconclusive | 4 | 0 |  |
| Total no of abnormal subjects | 44 of 45 | 15 of 19 |  |

Twenty-five patients could not expel BET in 2 minutes. All 19 control subjects expelled BET. This resulted in 51.0% sensitivity, 100% specificity, 64.7% accuracy, and AUC 0.76. Hence, BET detects just over half of the patients but provides a perfect classification of control subjects. The AUC indicates fair discriminative ability. Of the 25 patients who did not expel BET, 15 could not expel Feco whereas ten patients could expel Feco. Finally, we analyzed the two conditions where ARM and BET were both abnormal or just one of them was abnormal. For both ARM or BET to be abnormal, the sensitivity and specificity were 50% and 100% with accuracy and AUC of 66% and 0.75. For either test to show abnormal results, the sensitivity and specificity were 100% and 21% with accuracy and AUC of 75% and 0.61.

## Discussion

Major accomplishments of this exploratory study were 1) defining simple Feco cut-off values on the parameter level, 2) creation of the preload-afterload diagram with limits for abnormality, which constitute a new mechanical phenotyping tool, and 2) the relaxation diagram generated from front pressure during defecatory contractions. The loops in the diagram are a representation of defecatory performance and efficiency, and metrics were developed. Cut-off values were incorporated in the diagram. The patient group differed from control subjects and distinct Feco dyssynergia phenotypes were demonstrated for the patient group, constituting multiple subtypes. Statistical analysis of ROC curves based on the preload-afterload diagram and ARM-BET showed that Feco had significantly better apparent specificity and positive likelihood ratio compared with ARM in this population. Feco showed significantly better apparent sensitivity and negative likelihood ratio compared with BET. To distinguish the preload-afterload plot with limits for abnormality from previously published data on preload-afterload properties, it will be referred to as the G-Nom.

### Pathophysiological aspects of dyssynergic defecation

The diagnosis of chronic constipation and in particular DD is made from the patient’s description of the symptoms, symptom scoring questionnaires, physical examination by rectal exploration, and functional testing. DD continues to be a diagnostic challenge [4,34]. DD is believed to be the result of pelvic floor dysfunction. Effective treatment depends on determination of the cause and identification of the failing components in the defecatory mechanism. Mechanical phenotype-guided biofeedback is a potential application which would require prospective validation. This may single out those who may benefit from biofeedback training and define the specific component of the continence mechanism to target with different biofeedback modes including targeting anal sphincter relaxation, puborectalis relaxation, and rectal sensorimotor function [4,32,35].

Current state-of-the-art technologies, i.e., ARM, BET and defecography face problems because the results often are not in agreement and correlation with symptoms is low. Furthermore, it is well-established that ARM has a very low specificity, i.e., many control subjects (85-90%) exhibit a dyssynergic pattern [34,36]. ARM, BET and defecography have contributed significantly to our understanding of defecatory physiology but data must be interpreted with caution, and there is increasing concern on the clinical impact of ARM [34,36]. The main issue with ARM is likely that it is not a defecatory test, rather it simulates defecation and catheter stiffness may impact results, e.g., often the rectoanal pressure gradient shows unexpected results [26,31,34,36]. On the contrary, BET and defecography are defecation tests where the balloon or fluid installed in rectum are attempted to be evacuated. However, these tests have other limitations, e.g. defecography is not readily available and expensive and like BET, it does not measure pressures. For the same reason, the field has an unmet need for innovation of devices and protocols. Examples of recent innovations are combined manometry-defecography and Feco.

Despite the limitation with ARM and subtyping of DD patients, Rao and coworkers worked out a popular classification for dyssynergia with four subtypes of pelvic floor dyssynergic defecation based on ARM. This 2x2 square classification is based on whether the patient can generate adequate expulsion pressure and relaxation of the anal sphincter [32,37]. Though the low specificity of ARM limits the conclusions that can be made for a patient [34,36], it is very useful to know whether the patient can or cannot generate high enough rectal pressure, exhibit paradoxical contractions, or can relax the anal sphincter. Together with other tests, this gives an integrated input to diagnosis. The comparison of the Rao subtyping with the subtyping provided in this study is discussed below.

Feco is by now a well-established bionic test of anorectal function with FDA clearance and a significant number of publications including reporting of clinical trials. It is an insertable device that integrates elements of most current tests, e.g., it measures pressures, rectal sensitivity, and expulsion time. Furthermore, some embodiments include measurements of device bending (a proxy of the anorectal angle) and impedance planimetry for measurement of rectal and anal diameters [30,31]. Hereby, it integrated ARM, BET, defecography and the Functional Luminal Imaging probe (FLIP). The big difference from ARM is that Feco is simulated feces (in contrast to ARM simulated defecation) and it measures axial pressures, i.e., pressures in the direction of the defecatory trajectory. The measurement of axial pressures enables assessment of pressure-based indicators of propulsion and resistance in a way that is not possible with any other current test. This led to the invention of the preload-afterload diagram for defecatory dynamics. It plots the resistance of the anal canal as function of the propulsion created by abdominal-rectal muscle action. Feco measures the preload and afterload with the rear and front pressure sensors that are aligned with the defecatory trajectory. The concept is borrowed from cardiology where its significance cannot be underestimated [2,38]. Further details on how to interpret the diagram is provided in the Supplementary material. This is not the first time the preload-afterload diagram has been published. It was used in several small clinical trials to differentiate FI and constipation patients from control subjects and for subtyping [26,27,29]. It was evident from a previous small-scale study that multiple DD subtypes exist. The current study goes well beyond previous studies by using data from larger material which enables determination of limits of what can be regarded as normal and abnormal.

Several subtypes were defined from this study. The three most obvious and significant subgroups were dyssynergic pattern, straining, and low-pressure evacuators. Other subtypes were high pressure evacuators, hyposensitive patients and patients with a normal profile. There was significant overlap between groups of patients. Figure 6 shows a schematic of the distribution as a subtyping matrix. This provides some guidelines towards future phenotype-guided biofeedback therapy and prediction strategies though this topic needs separate studies.

One question to ask, how does the proposed subgroups relate to the Rao dyssynergia classification that is based on the factors pressure-based indicators of propulsion and anal relaxation. In brief, Rao type I patients can generate an adequate propulsion but have paradoxical contraction, type II patients cannot generate adequate pressure and have paradoxical contractions, type III patients generate adequate propulsion but have impaired anal sphincter relaxation, and type IV patients have inadequate propulsion and impaired anal sphincter relaxation. Clearly those of our patients who were in the low-pressure category correspond with Rao type II or IV. In our material, nine patients did not show adequate anal relaxation and therefore correspond to Rao type IV and the eight others to type II. Of the patients with adequate defecation pressure, 23 had anal sphincter relaxation whereas 9 did not. The data provided in Results also provides numbers for patients with paradoxical contractions, i.e., our cohort has patients that fall into all four of the Rao subtypes. However, our classification system seems more nuanced as there are more subgroups and combinations of subgroups. It is more than a 2x2 table. Future large-scale studies must be conducted to reveal whether such subgroups have any clinical significance, for example for an application with prediction and phenotype-guiding therapies.

### Comparative aspects

Previous studies have shown good agreement between the expulsion time of Feco and BET and between the anorectal angle measured by Feco and defecography [26–28,39,40]. In other words, defecation tests agree. The association between Feco and ARM is more complex as the two technologies are distinctly different and give different results as outlined in previous studies [26–31]. For the same reason, we did not compare any individual metrics between ARM and Feco in this study. We compared overall data on normality/abnormality. Feco showed better ROC characteristics to ARM and BET separately. This was mainly due to a much better specificity, resulting in higher AUC. If ARM and BET were combined the ROC characteristics were worse (not shown in the figure).

### Limitations of study

This study has several limitations worthwhile discussing.

The study was done entirely in an Asian population. Only sparse literature exists on differences in GI function between races, but we cannot exclude differences. Hence, studies mirroring this study must be done in more diverse populations. Furthermore, it is a limitation that all studies were done at a single site. Future studies should include multiple sites.

Several diagnostic thresholds were derived and evaluated in a relatively small population, particularly the 19 healthy controls. This raises concerns about overfitting and potentially too optimistic or pessimistic estimates of diagnostic accuracy. Therefore, validation is needed in a larger cohort for the limits and performance reported in the present study before clinical implementation. The same extends to the identification of distinct defecatory phenotypes. Substantial overlap exists between the proposed phenotype categories. Thus, it requires further studies for evaluation of whether they represent independent pathophysiological subtypes or overlapping physiological abnormalities. From the data it appears that the subtypes are not mutually exclusive. Furthermore, reproducibility and interobserver agreement must be established.

The data are based on pressure data from the front and rear sensors since this study used an early version of the device. It is possible that anorectal angle and anal diameter that are measured by the newest Feco version can add information of significance and further improve sensitivity and specificity. A much larger material would be more powerful and should be aimed for in future studies. It will fill in those fields in the subtyping matrix that did not have any patients. The power is limited with only 49 DD patients and 19 controls, especially for multiple subgroups using a combined logistic regression model.

Patient inclusion was based entirely on clinical symptoms suggestive of dyssynergic defecation rather than a pre-established physiological diagnosis of dyssynergic defecation, e.g., the Rome IV criteria recommend that two out of three tests are abnormal. This strategy was chosen deliberately to allow for unbiased ROC curve construction and diagnostic performance evaluations without introducing circular reasoning or selection bias. The study design could not have been done any other way since ROC analysis would not be possible if it was a criterium that patients would have abnormal ARM and normal subjects would have normal ARM parameters. Furthermore, ARM is merely one of three tests where two are required in the Rome IV criteria for showing abnormality for diagnosis of constipation. It is worthwhile noticing that Feco as well as ARM showed abnormalities in most patients, hence, the patients had clear signs of defecatory disorder. However, because symptoms of dyssynergic defecation overlap significantly with symptoms of other forms of chronic constipation, our findings primarily reflect the test’s ability to discriminate between symptomatic patients and healthy controls. Future studies in a broader, heterogeneous cohort of all constipation phenotypes are necessary to determine the specific diagnostic accuracy in differentiating dyssynergic defecation from non-dyssynergic functional constipation.” It may also be argued that the definition of abnormal anorectal manometry is too broad since some abnormalities are not alone associated with dyssynergic defecation. However, we used currently accepted criteria. Furthermore, the study used water-perfused manometry rather than solid-state catheters. Water-perfused system ARM systems have slightly lower accuracy but correlate well to solid-state ARM.

Despite being performed in accordance with current clinical guidelines, ARM unexpectedly demonstrated an impaired relaxation percentage in two healthy control subjects. While a completely absent RAIR is highly specific and typically restricted to neurogenic pathologies, a blunted or reduced relaxation percentage can occasionally occur in asymptomatic individuals. This sub-optimal relaxation in controls is relatively unusual but is often attributed to transient physiological factors.

The front-pressure-based index of relaxation metric tracks peak front pressure across successive contractions, and pressures after successful evacuation are assigned zero. A decline can therefore reflect **earlier evacuation** as well as lower peak pressure in contractions that occurred. However, this did not affect the c50% reduction criteria. The study did not provide comparison with defecography which is also used for diagnostics of constipation. Though Feco and defecography studies have shown agreement [39,40], comparative studies on ROC characteristics are warranted.

### Conclusions and future aspects

We demonstrated successful and safe application of Feco in cohorts of DD patients and control subjects in this exploratory study. Defecatory performance and relaxation efficiency were assessed, metrics were developed, and limits defined for abnormality. Previous studies have developed quite complex Feco metrics such as numerous computed defecation indices as the performance parameters. The advantage of the present study is the simplicity of the diagram and metrics, i.e., they are easier to understand and clinically applicable. The Feco subtyping capability and difference in performance compared to current state-of-the-art technology are evident from the data. We found some alignment and agreement with the Rao dyssynergia classification but the new classification when fully developed and tested for clinical significance may become much more nuanced. Further studies on larger cohorts of patients from multiple sites are needed. The present study establishes the foundation for future use of Feco for diagnostics of defecatory disorders. The potential translational outcome is a new bionics platform that does not require expensive capital equipment and testing for anorectal dysfunction in patients with dyssynergic defecation. The mechanical phenotyping technology has the potential to become a new clinical decision support tool for differentiating subtypes of dyssynergic defecation.

## Data Availability

All data produced in the present study are available upon reasonable request to the authors

## Supplementary material

### The preload-afterload concept

In cardiology, preload–afterload plots are widely used to illustrate the relationship between filling pressures (preload) and the resistance against ejection (afterload), thereby helping to characterize ventricular performance under varying loading conditions. This same conceptual framework can be translated to Fecobionics studies of anorectal function, where the rectum can be thought of as the “ventricle” and the anal canal as the “outflow tract.” Preload corresponds to rectal filling and driving forces created by rectal contractions or abdominal muscle contractions, while afterload primarily represents the anal canal resistance and outlet pressure that the rectum must overcome during defecation. By constructing preload–afterload plots from dynamic Fecobionics measurements, investigators can quantify how rectal pressure generation, compliance, and contractile coordination interact with outlet resistance. Such plots provide a compact graphical means of characterizing normal and disordered defecatory mechanics, allowing differentiation between conditions dominated by impaired rectal propulsive forces versus those caused by excessive outlet resistance. In this way, preload–afterload analysis brings a cardiology-inspired systems approach to understanding anorectal physiology and pathophysiology.

**Supplementary figure 1.**
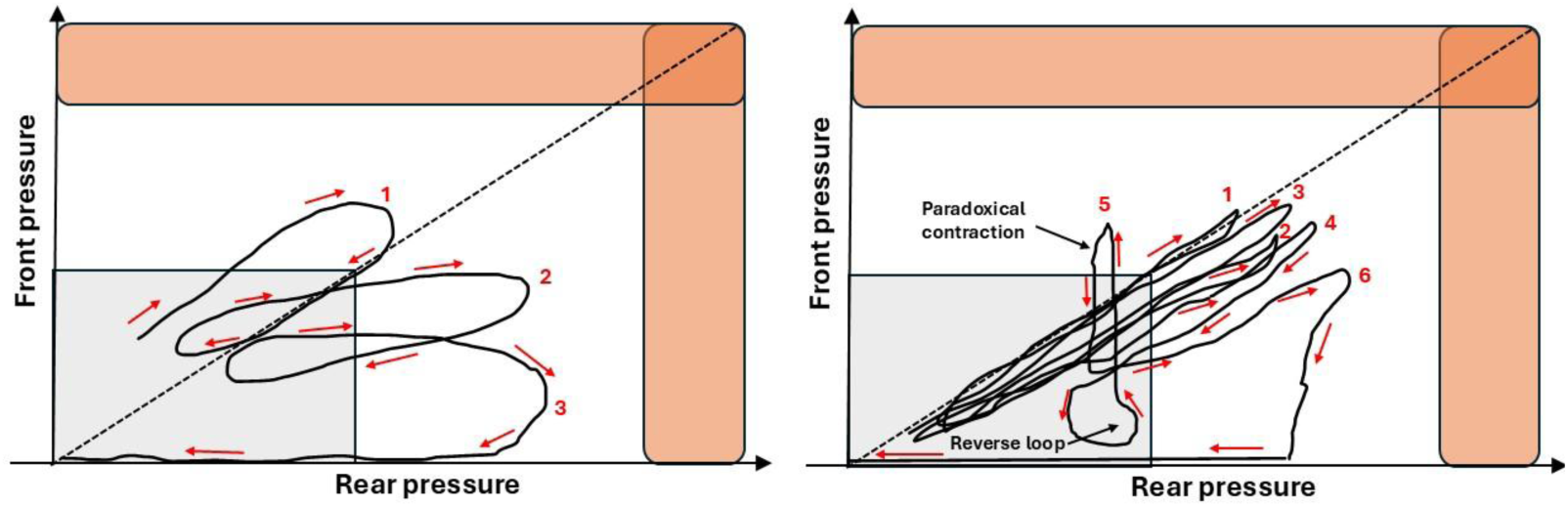
Rear pressure is considered a measure of the driving force (preload) whereas front pressure is a measure of the anal resistance (afterload). Plotting the front pressure as function of rear pressure provides detailed data on the two counteracting forces. The diagram to the left shows a tentative normal curve. The clockwise loops are progressively showing higher driving force but ess resistive force, which is analogous with coordination between pressure build up and anal relaxation. When the front pressure reaches zero, it measures atmospheric pressure, i.e., is outside the anal verge. This is followed by a steep decrease in rear pressure. When the rear pressure is also zero, the device is fully expelled. The numbers indicate contractions 1 to 3 and the arrows show the progression with time. The diagram to the right illustrates disordered defecation. The pattern is more complex than in the left diagram. The first four contractions are of the straining type without significant anal relaxation. This is followed by some anal relaxation, but the pattern becomes dyssynergic due to the reverse loop (counterclockwise loop) and the paradoxical contraction. Many of such patients will not be able to evacuate the device. In this example evacuation occurs after the sixth contraction.

## Acknowledgements

Research reported in this publication was supported by the National Institutes of Health under Award Number OT2OD025308, OT2ODO28203, 1R44DK129097-01, R01DK125657, R01DK131488, and R01DK134689. The Chinese University of Hong Kong (strategic recruitment funding), RCG grant #14106717, and the National Natural Science Foundation of China grant # 11902057. Dr. Kaori Futaba, WingWa Leung, and Cherry Wong are acknowledged for helping with the studies.

## Data availability statement

Access to data can be granted upon reasonable request, which should be directed to the corresponding author.

## Author contributions

HG and DS designed the study and advised the experimental work during the study period. G participated in most experiments. Data analysis was conducted by HY, DS and HG and interpreted by all authors. All authors had access to the data, revised the manuscript and approved the final version for submission. HG is guarantor of the article.

